# Hip Factors have Limited Associations with Pain and Function in People with Low Back Pain

**DOI:** 10.64898/2026.12.15.26370590

**Authors:** Kayla O. Krueger, Stacey Chen, Yi Kang, Molly C. Shepherd, Keith R. Lohse, Quenten L. Hooker, Linda R. van Dillen

## Abstract

**Objective:** To test the association between hip factors (i.e., hip passive range of motion, hip bony morphology, hip strength and a history of hip pain or injury) and low back pain (LBP) intensity and LBP-related functional limitations in people with LBP.

**Design:** Cross-sectional study

**Methods:** Data were analyzed for 79 people with LBP. Hip factors were measured using standardized clinical assessments. Low back pain intensity and LBP-related functional limitations were measured using the Numeric Rating Scale (NRS, 0-10) and the Modified Oswestry Disability Questionnaire (MODQ, 0-100%), respectively. Two separate multiple linear regression models examined the partial effects of variables representing each hip factor category on (1) average NRS and (2) MODQ scores. The models statistically controlled for age, sex and pain-related psychological distress. Psychological distress was measured with the Optimal Screening for Prediction of Referral and Outcome-Yellow Flag (OSPRO-YF) tool.

**Results:** None of the hip factors were significantly associated with average NRS score (all p-values ≥ 0.103). Hip strength was negatively associated with MODQ score (beta = -2.165, p-value = 0.034, partial r^2^ = 0.055). The OSPRO-YF score was positively associated with MODQ score (beta = 0.306, p-value = 0.001, partial r^2^ = 0.139).

**Conclusion:** There was a small association between hip strength and LBP-related functional limitations. None of the other hip factors examined were significantly associated with LBP intensity or LBP-related functional limitations. These findings suggest hip factors examined in the current study are not strongly associated with a person’s LBP presentation.

## Introduction

Low back pain (LBP) is one of the most prevalent and costly musculoskeletal conditions worldwide.^1,2^ For some people, LBP becomes a chronic or recurrent condition characterized by pain and functional limitations.^3,4^ While a number of studies have examined factors (e.g., lifestyle,^5^ psychological,^6^ neuromuscular^7^) that could contribute to LBP, there is no clear consensus about which factors should be prioritized in initial assessment and treatment.^8^

One set of factors commonly proposed to contribute to LBP are factors related to the hip.^9^ Hip factors in this context refer to structural or functional characteristics of the hip joint region. The major categories of hip factors include hip passive range of motion (PROM), hip bony morphology, hip strength, and a history of hip pain or injury. A number of studies have reported hip factors are altered (i.e., differ) in people with LBP compared to people without LBP.^10–14^ These reported group-level differences suggest that alterations in hip factors may be related to LBP. However, these reports do not indicate if, or to what extent, hip factors are associated with a person’s LBP intensity and LBP-related functional limitations (i.e., LBP presentation). Examination of such associations could provide greater insight into the clinical relevance of hip factors in people with LBP. Furthermore, understanding the extent of these associations could help clinicians determine which, if any, hip factors should be prioritized during the initial assessment and treatment of people with LBP.

To date, few studies have examined the association between hip factors and LBP intensity and LBP-related functional limitations. Additionally, among the studies that do examine these associations, most focus only on a single category of hip factors rather than multiple categories.^15^ Without controlling for the simultaneous effects of multiple categories of hip factors, it is difficult to determine which, if any, categories of hip factors uniquely contribute to a person’s LBP presentation.

We sought to address these gaps by systematically collecting measures in all major hip factor categories and testing their unique associations with LBP intensity and LBP-related functional limitations. We hypothesized that that lower values of hip PROM and hip strength would be associated with greater LBP intensity and LBP-related functional limitations (i.e., negative association). We hypothesized that greater values of alpha angle, an indicator of cam-type hip morphology, would be associated with greater LBP intensity and LBP-related functional limitation (i.e., positive association). Finally, we hypothesized that people with a history of hip pain or injury would report greater LBP intensity and LBP-related functional limitation (i.e., positive association). Results of this study could help clarify which, if any, hip factors examined should be prioritized in the initial assessment and treatment of people with LBP.

## Methods

### Participants

Eighty-four people with chronic or recurrent,^16^ non-specific LBP were recruited to participate in a laboratory-based cross-sectional study.^17^ Participants were recruited from the St. Louis metropolitan area. Inclusion and exclusion criteria for participants are provided in **TABLE 1**. The study was approved by the Washington University in St. Louis Institutional Review Board and all participants provided written informed consent.

**TABLE 1.** Study inclusion and exclusion criteria Criterion Description.

| **Criterion** | **Description** |
|---|---|
| **Inclusion** | Age of 18-65 years |
|  | Primary complaint of LBP between the region of T12 and the gluteal fold |
|  | On the day of testing, report an increase in LBP symptoms during a trunk movement test<sup>a</sup> |
|  | BMI ≤ 30 kg/m<sup>2</sup> |
|  | Stand and walk without assistance |
|  | Understand and sign a consent form |
| **Exclusion** | Currently in an acute LBP flare-up<sup>b</sup> |
|  | Current hip joint pain that exceeded current LBP |
|  | Current pregnancy |
|  | Diagnosed with or had a history of any of the following: |
|  | Serious spinal conditions (e.g., tumor or infection) |
|  | History of spinal surgery |
|  | Marked kyphosis or scoliosis |
|  | Spondylolisthesis |
|  | Spinal stenosis |
|  | Spinal instability |
|  | Spinal fractures or dislocations |
|  | Ankylosing spondylitis |
|  | Rheumatoid arthritis |
|  | Neurological disease which required hospitalization |
|  | Unresolved history of cancer |
|  | Osteoporosis |

Abbreviations: LBP, low back pain; T12, 12<sup>th</sup> thoracic vertebrae; BMI, body mass index
<sup>a</sup> Trunk movement tests included forward bend, return from forward bend, extension, and bi-directional lateral bend and rotation.
<sup>b</sup> A flare-up is a period in which LBP is markedly worse than is usual with an identifiable beginning and ending (if the flare-up has resolved).<sup>39</sup>

### Data collection

#### Self-report measures

Participants completed a demographic and LBP history questionnaire. The Optimal Screening for Prediction of Referral and Outcome Yellow Flag (OSPRO-YF) tool was used to assess pain-related psychological distress (score range: 6-89; higher scores indicate greater pain-related psychological distress).^18,19^ The Numeric Rating Scale (NRS) was used to assess current LBP and average, worst, and best LBP over the prior 7 days (score range: 0-10; 0 = no pain, 10 = pain as bad as can be). ^20,21^ The modified Oswestry Disability Questionnaire (MODQ) was used to assess LBP-related functional limitation (score range = 0-100%; higher scores indicate greater LBP-related functional limitation).^22^

#### Clinical examination

Participants performed six standardized trunk movement tests (forward bend, return from forward bend, extension, and bi-directional lateral bend and rotation) in standing. During each movement, participants reported if their LBP symptoms increased, decreased, or remained the same compared to standing.

#### Hip PROM and strength

A single trained examiner collected hip PROM and strength measures bilaterally for the following directions of movement: flexion, extension, abduction, adduction, medial rotation and lateral rotation. Specific protocols used to collect hip PROM and strength measurements were adapted from previously described methods,^23–25^ and can be found in **SUPPLEMENT 1.**

Briefly, hip PROM was measured using a standard 12-inch plastic goniometer (QualCraft; AliMed, Inc., Dedham, MA) or a digital inclinometer (Biokinetics Inc., Annapolis, MD). After recording the initial position of the hip, the examiner passively moved the hip to its end range of motion. End range of motion was defined as the point in which there was a firm end-feel or the hip could no longer be moved without movement of adjacent joints or regions. Hip PROM was calculated as the difference between the initial and final position of the hip, averaged across 3 trials.

Maximum isometric hip strength was measured using a hand-held dynamometer (microFET3; Hoggan Health Industries, West Jordan, UT). A strap was used to hold the dynamometer against the test limb at a predetermined location. After a submaximal trial, participants completed 3 maximal trials separated by a 15-second rest. Force (N, Newtons) was averaged across the maximal trials (i.e., *N̄*) and multiplied by the corresponding moment arm length (d, meters) to calculate torque (T, *N̄* x d). Torque was then normalized to body weight (BW, kilograms) and height (HT, meters): T_norm_=(*N̄* x d)/(BW x HT).

Intra-rater reliability of hip PROM and strength measures was tested in a sample of nine people with or without LBP. Intraclass correlation coefficients [ICC(3, k)] for the measures were all above 0.74, indicating moderate to excellent reliability.^26^

#### Hip radiography

To assess hip bony morphology, standing anteroposterior pelvic and bilateral 45° Dunn view radiographs were obtained using standardized protocols.^27^ A single, trained reader measured alpha angle bilaterally on each radiographic view, resulting in 4 measurements per participant.^28,29^ Alpha angle was used to describe the severity of femoral cam deformity associated with cam-type femoroacetabular impingement, with larger values indicating greater deformity.^30^ To arrive at a single measure for alpha angle, the larger measurement from the 2 radiographic views was selected for each hip, and these values then were averaged across sides.

#### History of hip pain or injury

A question on the demographic and LBP history questionnaire was used to identify whether participants had a history of hip pain or injury. Participants were asked to select from a list of 17 body areas which, if any, had a history of musculoskeletal pain or injury.

### Statistical analysis

All statistical analyses were performed using R 4.5.1 (R Core Team, 2026).^31^ Two separate multiple linear regression models were developed to examine the partial effects of variables representing each hip factor category on (1) average NRS score and (2) MODQ score. Hip PROM and strength were represented in each of the models using principal components (PCs) derived from principal components analysis (PCA). For each construct, an initial PCA was performed using left and right limb measures for all 6 directions of hip movement (i.e., flexion, extension, abduction, adduction, medial rotation and lateral rotation). Because left and right limb measures for each direction of movement loaded strongly together on each PC, left and right measures were averaged across limbs to obtain a single measure for each direction (e.g., flexion). A second PCA then was performed separately for hip PROM and strength using the 6 direction-specific measures. Before the analyses were performed, all hip PROM and strength measures were standardized to have a mean of 0.00 and a variance of 1.00. PCs were retained for subsequent analyses if they had an eigenvalue ≥ 2.00 and were located above the inflection point of the scree plot.^32^ Retained PCs were described based on the magnitude and direction of their loadings, with larger loadings indicating stronger representation of specific measures on the PC.^26^ In addition to PCA-derived variables, each model included a continuous measure of alpha angle and a binary measure of self-reported history of hip pain or injury. Age, sex and OSPRO-YF scores were included in the models as covariates. To determine our sample size, we conducted a sensitivity power analysis which indicated that, at α=0.05, a sample size of 79 would provide 80% power to detect a partial r² of 0.10 for an individual predictor, controlling for 3 covariates, in a multiple linear regression model. Thus, across different outcomes and predictors, N=79 participants in the analytic sample yields reasonable statistical power to detect small-to-moderate (or larger) associations. Given the exploratory nature of these analyses and no clear families of test in support of the same hypothesis, we did not correct for multiple comparisons and set the per comparison α=0.05. However, we did try reduce the number of tested variables in a given model – dimension reduction to obtain independent PCs for PROM and strength variables – and all tested models are reported with 95% confidence intervals to emphasize uncertainty around estimates.

## Results

### Participants

Eighty-four participants were recruited for this study. Three participants were excluded due to incomplete responses for the OSPRO-YF tool, and 2 were excluded due to missing hip radiography. Data from excluded participants was treated as missing at random, yielding 79 participants who were included in the analyses. Demographic and clinical characteristics of the sample are summarized in **TABLE 2**. Between-group comparisons of participant characteristics (included vs. excluded) yielded negligible-to-small standardized effect sizes across continuous and categorical variables (**SUPPLEMENT 2**).

**TABLE 2.**
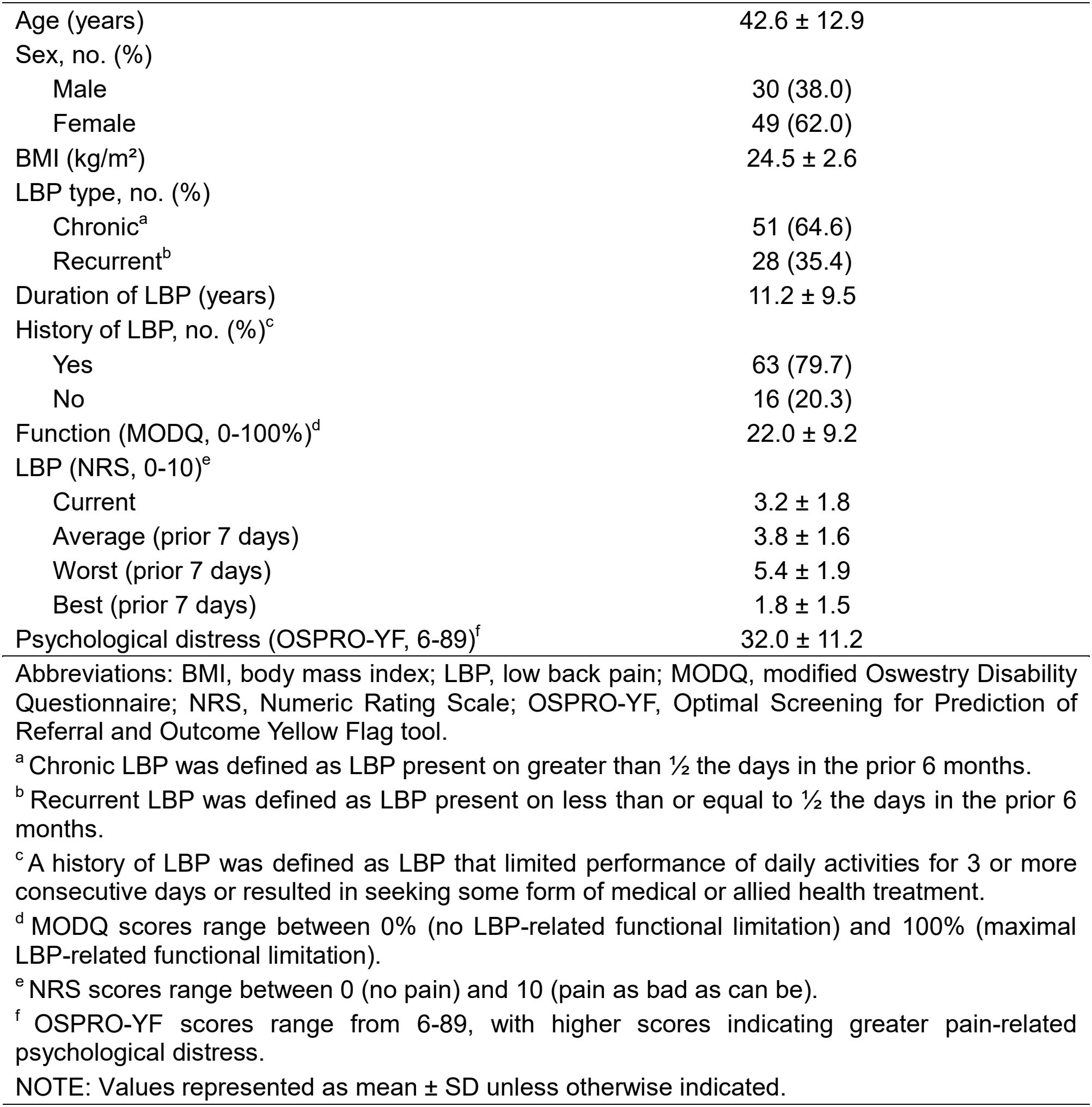
Demographics and clinical characteristics of study sample (n=79)

### Principal components analysis

#### Hip PROM

The eigenvalues and percent variance explained for the PCA of hip PROM measures were visualized using a scree plot (**SUPPLEMENT 3**). The first principal component (i.e., PC1) met the retention criteria and explained 36.7% of the total variance in the original measures. The hip PROM measures and their loadings on PC1 are listed in **TABLE 3**. Hip flexion and extension measures had large, positive loadings (range 0.54 to 0.83) on PC1. Hip abduction and adduction measures had large, negative loadings (range -0.55 to -0.87) on PC1. We interpret this PC as representing a sagittal vs frontal plane hip PROM profile, where higher PC scores correspond to greater hip PROM on measures in the sagittal plane and less hip PROM in the frontal plane.

**TABLE 3.** Loading matrix for PCA of hip PROM and strength measures.

| **Measure** | **PC1** | **PC2** | **PC3** | **PC4** | **PC5** | **PC6** |
|---|---|---|---|---|---|---|
| **PROM** |  |  |  |  |  |  |
| Flexion | **0.54** | **0.69** | 0.11 | 0.08 | 0.45 | 0.09 |
| Extension | **0.83** | 0.28 | 0.11 | 0.23 | -0.28 | -0.30 |
| Abduction | **-0.55** | 0.34 | -0.36 | **0.66** | -0.11 | 0.08 |
| Adduction | **-0.87** | 0.12 | 0.27 | 0.02 | 0.24 | -0.33 |
| Medial rotation | -0.39 | **0.61** | **0.57** | -0.20 | -0.31 | 0.13 |
| Lateral rotation | -0.15 | **0.51** | -0.71 | -0.44 | -0.07 | -0.09 |
| **Strength** |  |  |  |  |  |  |
| Flexors | **0.83** | 0.10 | **0.54** | 0.02 | 0.05 | 0.04 |
| Extensors | **0.86** | -0.39 | -0.10 | 0.27 | 0.11 | 0.15 |
| Abductors | **0.88** | -0.36 | <0.01 | -0.21 | -0.02 | -0.24 |
| Adductors | **0.92** | 0.05 | -0.08 | -0.13 | -0.30 | 0.18 |
| Medial rotators | **0.88** | 0.27 | -0.20 | -0.21 | 0.25 | 0.06 |
| Lateral rotators | **0.87** | 0.31 | -0.12 | 0.29 | -0.08 | -0.19 |

Abbreviations: PCA, principal component analysis; PC, principal component; PROM, passive range of motion
NOTE: Numbers represent loading coefficients of hip PROM and strength measures. **Bold** font indicates large loading coefficient with a magnitude ≥ 0.5.<sup>26</sup>

#### Hip strength

The eigenvalues and percent variance explained for the PCA of hip strength measures were visualized using a scree plot (**SUPPLEMENT 3**). The first principal component (i.e., PC1) met the retention criteria and explained 76.4% of the total variance in the original measures. All strength measures had large, positive loadings on PC1 (range: 0.83 to 0.92) (**TABLE 3**). We interpret this PC as representing general hip strength across all tested directions, where higher PC scores correspond to greater overall hip strength across measures.

### Multiple regression analysis

A description of independent and dependent variables included in the models are provided in **SUPPLEMENT 4**.

#### NRS model performance

None of the hip factors were significantly associated with average NRS score (all p-values ≥ 0.103, **TABLE 4**). Scatterplots of hypothesized associations between each hip factor category and NRS score are provided in **SUPPLEMENT 5**.

**TABLE 4:** Results of NRS multiple linear regression model.

| **Parameter** | **Beta coefficient** | **CI (95%)** | **p-value** | **Partial r-squared (*r*<sub>*p*</sub><sup>2</sup>)<sup>a</sup>** | **VIF<sup>b</sup>** |
|---|---|---|---|---|---|
| Intercept | 4.306 | (1.573, 7.038) | 0.002 |  |  |
| Hip Factors |  |  |  |  |  |
| Hip PROM PC1<sup>c</sup> | -0.242 | (-0.587, 0.104) | 0.168 | 0.024 | 1.05 |
| Hip strength PC1<sup>c</sup> | -0.309 | (-0.681, 0.064) | 0.103 | 0.039 | 1.21 |
| Alpha angle | 0.002 | (-0.026, 0.031) | 0.867 | <0.001 | 1.06 |
| History of hip pain or injury | -0.326 | (-1.023, 0.372) | 0.355 | 0.010 | 1.04 |
| Covariates |  |  |  |  |  |
| Age | -0.016 | (-0.045, 0.013) | 0.263 | 0.044 | 1.21 |
| Female | -0.543 | (-1.312. 0.225) | 0.163 | 0.029 | 1.23 |
| OSPRO-YF score | 0.016 | (-0.017, 0.050) | 0.340 | 0.014 | 1.25 |

Abbreviations: NRS, numeric rating scale; CI, confidence interval; VIF, variance inflation factor; PROM, passive range of motion; PC, principal component; OSPRO-YF, Optimal Screening for Prediction of Referral and Outcome Yellow Flag Tool
<sup>a</sup> The proportion of variance that is uniquely explained by an individual predictor, after accounting for the effects of the other predictors included in the model.
<sup>b</sup> A measure of multicollinearity among predictor variables; values > 5 suggest potential collinearity among predictors
<sup>c</sup> Scaled to have unit variance (i.e., SD=1)
NOTE: Bold font indicates significance at p ≤ 0.05; all variables are unstandardized unless otherwise reported.

#### MODQ model performance

Hip strength PC1 was negatively associated with MODQ score (beta = -2.165, p = 0.034). Thus, participants with greater general hip strength tended to report less LBP-related functional limitations. None of the other hip factors examined were statistically significant (all p’s ≥ 0.057, **TABLE 5**). The OSPRO-YF score was positively associated with MODQ score (beta = 0.306, p = 0.001) (**TABLE 5**). This means that participants with greater pain-related psychological distress tended to report greater LBP-related functional limitations. Scatterplots of hypothesized associations between each hip factor category and MODQ score are provided in SUPPLEMENT 5.

**TABLE 5:**
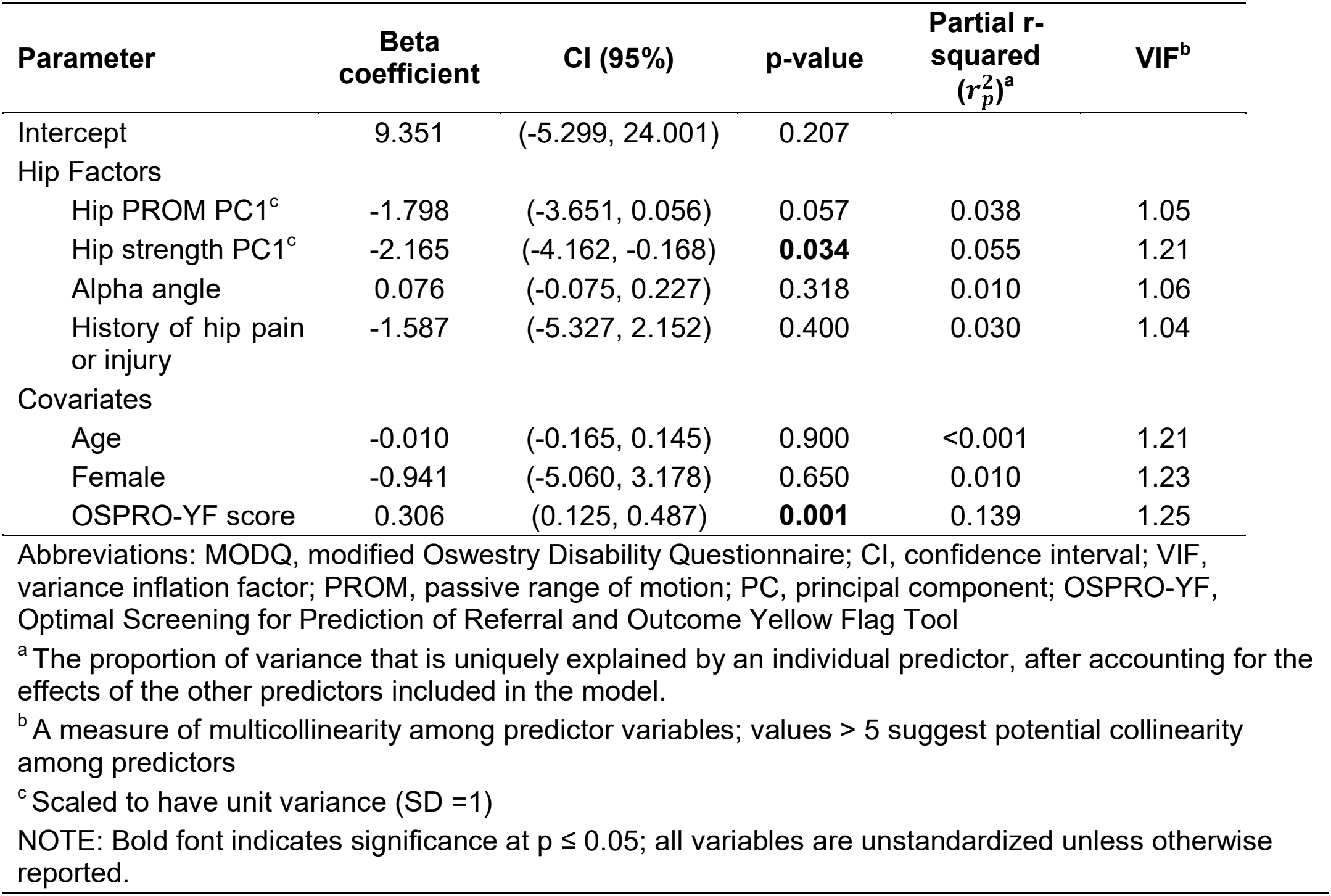
Results of MODQ multiple linear regression model.

| **Parameter** | **Beta coefficient** | **CI (95%)** | **p-value** | **Partial r-squared (*r*<sub>*p*</sub><sup>2</sup>)<sup>a</sup>** | **VIF<sup>b</sup>** |
|---|---|---|---|---|---|
| Intercept | 9.351 | (-5.299, 24.001) | 0.207 |  |  |
| Hip Factors |  |  |  |  |  |
| Hip PROM PC1<sup>c</sup> | -1.798 | (-3.651, 0.056) | 0.057 | 0.038 | 1.05 |
| Hip strength PC1<sup>c</sup> | -2.165 | (-4.162, -0.168) | **0.034** | 0.055 | 1.21 |
| Alpha angle | 0.076 | (-0.075, 0.227) | 0.318 | 0.010 | 1.06 |
| History of hip pain or injury | -1.587 | (-5.327, 2.152) | 0.400 | 0.030 | 1.04 |
| Covariates |  |  |  |  |  |
| Age | -0.010 | (-0.165, 0.145) | 0.900 | <0.001 | 1.21 |
| Female | -0.941 | (-5.060, 3.178) | 0.650 | 0.010 | 1.23 |
| OSPRO-YF score | 0.306 | (0.125, 0.487) | **0.001** | 0.139 | 1.25 |

Abbreviations: MODQ, modified Oswestry Disability Questionnaire; CI, confidence interval; VIF, variance inflation factor; PROM, passive range of motion; PC, principal component; OSPRO-YF, Optimal Screening for Prediction of Referral and Outcome Yellow Flag Tool
<sup>a</sup> The proportion of variance that is uniquely explained by an individual predictor, after accounting for the effects of the other predictors included in the model.
<sup>b</sup> A measure of multicollinearity among predictor variables; values > 5 suggest potential collinearity among predictors
<sup>c</sup> Scaled to have unit variance (SD =1)
NOTE: Bold font indicates significance at p ≤ 0.05; all variables are unstandardized unless otherwise reported.

## Discussion

The purpose of this study was to test which, if any, hip factors were uniquely associated with LBP intensity and LBP-related functional limitations. Based on our findings, our central hypothesis that variables representing each major hip factor category would be associated with LBP intensity and LBP-related functional limitations was only partially supported. Specifically, none of the hip factors were significantly associated with average NRS score. However, we observed a small, negative association between hip strength and MODQ score such that higher MODQ scores were associated with lower hip strength. These findings suggest that hip factors examined in the current study may not be the priority to initially assess and potentially treat in people with LBP.

In the current study, we examined the association between multiple categories of hip factors and LBP intensity using a multiple linear regression model adjusting for age, sex and pain-related psychological distress. Our findings indicate that although alterations in hip factors may be prevalent among people with LBP, hip factors do not appear to contribute uniquely to LBP intensity. A study by Schönnagel et al.^15^ used a multiple linear regression model to examine the association between hip and spine AROM and LBP intensity. Similar to the current study, the investigators developed variables to represent range of motion across the 3 primary planes of movement and adjusted for common demographic and clinical characteristics. The authors reported that none of the variables representing hip AROM were significantly associated with LBP intensity.^15^ Thus, our findings add to previous work by identifying that hip PROM is not associated with LBP intensity, further suggesting that hip PROM may not explain LBP intensity when controlling for other factors.

The PC representing general hip muscle strength (i.e., hip strength PC1) was significantly associated with LBP-related functional limitations, measured by the MODQ. While statistically significant, the observed association between hip muscle strength and MODQ scores was small. For example, someone one-standard deviation higher on the hip strength score would tend to score 2.165 points lower (i.e., better) on the MODQ. Given that the minimal detectable change of MODQ is 10.5 points, the observed association may have limited clinical relevance.^33^ After controlling for the effects of the other hip measures and covariates included in the model, the partial r² of 0.055 indicates that hip strength PC1 explained 5.5% of the variance in MODQ scores, representing a small effect size.^26^ These results suggest that while hip strength contributes to LBP-related functional limitations, it only explains a small portion of the overall variance.

To account for the potential effect of psychological factors on functional limitations, the OSPRO-YF tool was included in the model to predict MODQ scores. We observed that the OSPRO-YF score was positively associated with MODQ score, indicating that people reporting greater pain-related psychological distress tended to report greater LBP-related functional limitations. The partial r² of 0.139 indicates that OSPRO-YF scores explained 13.9% of the variance in MODQ scores, independent of the effects of other hip factors and covariates. The variance in MODQ scores explained by OSPRO-YF scores in the current study is lower than what has been reported in previous research. Specifically, a study by Lentz et al.^18^ examined the concurrent validity of the 7-, 10- and 17-item versions of the OSPRO-YF tool in a cohort of people with musculoskeletal pain conditions. After adjusting for demographics, clinical characteristics, and condition type, Lentz et al. reported that the tool explained an additional 25.8% to 36.7% of the variance in functional limitations, depending on the version of the OSPRO-YF tool used. When all other aspects of data are held constant, the magnitude of an observed association is greater if there is a greater range of values among the observations than if there is a smaller range of values among the observations.^34,35^ Therefore, the relatively higher proportion of variance explained in the Lentz et al. study may be due, in part, to differences in the study samples, such as the inclusion of participants with a broad range of musculoskeletal conditions that could increase the range in both OSPRO-YF and functional limitation scores.

## Limitations

This study has limitations that should be considered. First, we used PCA to reduce the number of predictors representing hip PROM and strength in each of the multiple linear regression models. Reflecting the goal to reduce the number of predictors included in the models, PCs were retained only if they had an eigenvalue ≥ 2.00 and were located above the inflection point of the scree plot. This criterion was selected to ensure that only PCs that accounted for at least twice the variance of any one of the original measures were included in the analysis. By reducing the number of variables using this approach, however, it is possible that unique variance specific to an individual measure or plane of motion may not have been fully represented in the models. Second, our sample was restricted to participants aged 18-65, which may limit the generalizability of our findings to older adults with LBP. People over the age of 65 are likely to experience structural and functional changes in the hip.^36–38^ Thus, the observed relationship between hip factors and LBP intensity and LBP-related functional limitation may be greater in the over-65 population compared to the sample in the current study.

## Conclusion

None of the major categories of hip factors were uniquely associated with LBP intensity. Hip strength was significantly associated with LBP-related functional limitations, although the magnitude of the effect was small. Taken together, these findings suggest that the hip factors examined in this study are not strongly associated with a person’s LBP intensity or functional limitations.

## Data Availability

Deidentified data supporting the findings of this study are available from the corresponding author upon reasonable request for scientifically appropriate research purposes, subject to applicable ethical and institutional requirements.

