## Supplement 1 for "Hip Factors have Limited Associations with Pain and Function in People with Low Back Pain"

#### Hip PROM measurement protocol

##### Equipment

a. Tape measure

b. Marker or Sharpee

c. Standard 12” plastic goniometer (QualCraft; AliMed, Inc, Dedham, MA)

d. Digital inclinometer (Biokinetics Inc., Annapolis, MD)

e. 2 towels

##### General procedures

a. The participant should be barefoot.

b. With the participant seated, use the tape measure to mark locations for inclinometer placement on both limbs.

   i. 5 cm proximal to proximal pole of the medial malleolus

   ii. 5 cm proximal to proximal pole of the lateral malleolus

   iii. 5 cm proximal to superior pole of the patella

c. Demonstrate the measurement procedure and device use (i.e., goniometer or digital inclinometer) to the participant.

d. Position the limb in starting position.

e. Stabilize the pelvis and adjacent joints, when appropriate, using manual pressure.

f. While the research assistant maintains position of the limb, complete the initial measure.

g. Place the joint in the final position.

h. While the research assistant maintains position of the limb, complete the final measure.

i. Record the difference between the initial position and the final position of the joint.

j. Hip motions to measure:

   i. Flexion

        ii. Extension
        iii. Abduction
        iv. Adduction
        v. Medial rotation
        vi. Lateral rotation

#### Specific procedures

a. Flexion

    i. Starting position of participant: Supine with the pelvis in neutral, knees extended and hips in 0° abduction, adduction and rotation.

    ii. Stabilization: Place one hand under the lumbar spine or on the anterior aspect of the pelvis to prevent posterior pelvic tilt. Keep the contralateral limb flat on the table in neutral position to provide additional stabilization.

    iii. Test motion: Flex the hip toward the chest until there is a firm end-feel or motion of the pelvis is noted. Allow the knee to flex passively during the motion to reduce tension in the hamstring muscles.

    iv. Inclinometer position:

        1. Align the lower edge of the inclinometer with the mark superior to the pole of the patella. Apply slight pressure to account for any angulation caused by the quadriceps muscle.

        2. Push button twice to get final angle. The first records the start position, the second provide the amount of change from the first measure to the second measure.

    v. Record: Final angle measure.

b. Extension

    i. Starting position of participant: Place the participant in a seated position at the end of the table, with lower thighs, knees and legs off the table. Assist the participant into a supine position by supporting the upper back and flexing the hips and knees. Place one hand under the participant’s lumbar spine and slowly flex and extend both hips until the lumbar spine lies flat and parallel with the table surface. Once the spine is flat against the table, instruct the participant to hold the non-test hip in place to help maintain the spine position. Finally, position the test hip in 15° abduction and 0° rotation with the knee in extension.

   ii. Stabilization: Place one hand on the anterior aspect of the pelvis to prevent anterior pelvic tilt.

   iii. Test motion: Extend the hip by slowly lowering the thigh toward the table until there is a firm end-feel or motion of the pelvis or adjacent joints is noted.

   iv. Inclinometer position:

      1. Align the lower edge of the inclinometer with the mark superior to the pole of the patella. Apply slight pressure to account for any angulation caused by the quadriceps muscle.
      2. Push button twice to get final angle. The first records the start position, the second provide the amount of change from the first measure to the second measure.

   v. Record: Final angle measure.

c. Abduction

   i. Starting position of participant: Supine with the pelvis in neutral, knees extended and hips in 0° flexion, extension and rotation.

   ii. Stabilization: Place one hand on the lateral aspect of the pelvis to prevent pelvic tilt or rotation. Monitor for lateral flexion of the trunk.

   iii. Test motion: Abduct the hip by moving the lower extremity laterally until there is a firm end-feel or motion of the pelvis is noted.

   iv. Goniometer alignment:

        1. Axis of rotation: ASIS of the extremity being measured
        2. Stationary arm: Aligned with an imaginary horizontal line extending between the left and right ASIS
        3. Movement arm: Aligned with the anterior midline of the femur. Use the midline of the patella for reference.
    v. Record: Final angle measure.

d. Adduction
    i. Starting position of participant: Supine with the pelvis in neutral, knees extended and test hip in 0° flexion, extension and rotation. Position the non-test hip in slight abduction to provide sufficient space to complete the full ROM in adduction.
    ii. Stabilization: Place one hand on the lateral aspect of the pelvis to prevent pelvic tilt or rotation. Monitor for lateral flexion of the trunk.
    iii. Test motion: Adduct the hip by moving the lower extremity medially toward the contralateral extremity until there is a firm end-feel or motion of the pelvis is noted.
    iv. Goniometer alignment:
        1. Axis of rotation: ASIS of the extremity being measured.
        2. Stationary arm: Aligned with an imaginary horizontal line extending between the left and right ASIS.
        3. Movement arm: Aligned with the anterior midline of the femur. Use the midline of the patella for reference.
    v. Record: Final angle measure.

e. Medial rotation
    i. Starting position of participant: Prone with the pelvis in neutral. Position the test limb with the hip in 0° flexion, extension, abduction and adduction, and the knee in 90° flexion. Position the non-test limb with the hip in 0° flexion, extension, abduction, adduction, and rotation, and the knee in full extension.

      ii. Stabilization: Place one hand on the sacrum to prevent pelvic tilt or rotation.
      iii. Test motion: Medially rotate the hip until there is a firm end-feel or motion of the pelvis or adjacent joints is noted.
      iv. Inclinometer position:
         1. Align the lower edge of the inclinometer with the mark proximal to the medial malleolus.
         2. Push button twice to get final angle. The first records the start position, the second provide the amount of change from the first measure to the second measure.
      v. Record: Final angle measure.
   f. Lateral rotation
      i. Starting position of participant: Prone with the pelvis in neutral. Position the test limb with the hip in 0° flexion, extension, abduction and adduction, and the knee in 90° flexion. Position the non-test limb with the hip in 0° flexion, extension, abduction, adduction, and rotation, and the knee in full extension.
      ii. Stabilization: Place one hand on the sacrum to prevent pelvic tilt or rotation.
      iii. Test motion: Laterally rotate the hip until there is a firm end-feel or motion of the pelvis or adjacent joints is noted.
      iv. Inclinometer position:
         1. Align the lower edge of the inclinometer with the mark proximal to the lateral malleolus.
         2. Push button twice to get final angle. The first records the start position, the second provide the amount of change from the first measure to the second measure.
      v. Record: Final angle measure.

### Hip strength measurement protocol

#### Equipment

a. Tape measure

b. Marker or Sharpee

c. Standard 12” plastic goniometer (QualCraft; AliMed, Inc, Dedham, MA)

d. Handheld dynamometer (*microFET3*; Hoggan Health Industries, West Jordan, UT)

e. 5 pillows

f. 2 towels

g. Vacuum lifter

h. 1-2 straps

#### General procedures

a. The participant should be barefoot.

b. With the participant seated, use the tape measure to mark locations for dynamometer placement on both limbs.

   i. 5 cm proximal to proximal pole of the medial malleolus

   ii. 5 cm proximal to proximal pole of the lateral malleolus

   iii. 5 cm proximal to superior pole of the patella

      1. Extend mark to lateral and posterior thigh by wrapping tape measure around circumference of thigh

c. With the participant standing, make the following measures on the right limb:

   i. Length of femur

      1. Distance from the most superior point of the greater trochanter to the mark on the lateral thigh extended from mark 5 cm proximal to superior pole of the patella.

   ii. Length of tibia

            1. Distance from the knee joint line to the mark 5 cm proximal to the medial malleolus.

d. The handheld dynamometer will be used to measure force using a make test. Straps will be used to stabilize the dynamometer and provide external resistance to the participant. Straps and dynamometer should be positioned such that the resistance is applied perpendicular to the test limb.

e. Describe the testing procedures. Use of the device is demonstrated to the participant. The participant is then instructed in how to perform the test.

   i. “Once the dynamometer and straps are in place, I will ask you to push into the device as hard as you can.”

f. The lower edge of the dynamometer is placed at the appropriate mark (proximal to malleolus, proximal to patella or lateral thigh at proximal patellar mark extended).

g. The participant is allowed 1 warm-up submaximal repetition, to ensure comfortable positioning of the dynamometer. The most common locations that cause discomfort include:

   i. Bony prominence at the ankle during the hip rotation tests

   ii. Tendon of the hamstrings during hip extension

h. Be sure to explain to the participant, the importance of reporting discomfort.

   i. “I can adjust the device to make it more comfortable, so please let me know if you have any discomfort during any of these tests. This is important for two reasons. First, I don’t want to hurt you and second, if the device is uncomfortable, you will not be able to push as hard and therefore the test may not be valid.”

i. Three trials of each test will be performed with a 15 second rest between each test.

j. Verbal encouragement should be provided during the max trials. The Tester can estimate the 5 second hold. Time window on the dynamometer can be used to check duration of hold. Example words: PUSH; HOLD; GO; HARD AS YOU CAN; C’MON, C’MON.

      i. Note: be careful to pull the dynamometer away from the limb once the participant is instructed to relax. Bumping of the dynamometer on the limb, may reset the force value.

   k. Document the force value from the dynamometer, prior to setting dynamometer down. This is to avoid accidental resetting of the dynamometer.

   l. Document participant’s report of pain with each reposition of the participant.

   m. If patient demonstrates compensatory movements during a trial, the trial is stopped, the patient is reinstructed in the test and the trial is repeated.

   n. Verbal cues and/or physical demonstration may be used to instruct the participant in correcting the test.

   o. Hip muscle groups to be measured:

      i. Flexors

      ii. Extensors

      iii. Abductors

      iv. Adductors

      v. Medial rotators

      vi. Lateral rotators

#### Specific procedures

   a. Flexors

      i. Starting position of participant: Seated on a firm table with hips in 90° flexion and 0° abduction, adduction, and rotation; knees flexed to 90° over the edge of the table. If the femur is not in 90° flexion, place a towel roll under the distal end of the femur to maintain the femur in the horizontal plane.

      ii. Stabilization: Participant may hold onto the table for stability but not grip tightly. Monitor the spine for compensatory motion and correct if compensation is observed. Common compensations include trunk flexion or lean. Allow the contralateral foot to rest on a stool to provide additional stabilization.

   iii. Resistance: Lower edge of dynamometer is placed on the anterior aspect of the distal thigh at the mark superior to pole of the patella. Strap is secured around stationary device (e.g., table).

   iv. Instruction: “I’m going to count down from 3 and say go, when you hear the word go, gradually build up your force until you are pushing as hard as you can. This should take about 1-2 seconds. I will let you know when to stop pushing.”

   v. Measure to be used for torque calculation: Length of femur.

b. Extensors

   i. Starting position of participant: Prone with pelvis in neutral, knees extended and hips in 30° flexion and 0° abduction, adduction and rotation. Arms placed by sides. Head in a comfortable position.

   ii. Stabilization: Place one hand on the posterior aspect of the pelvis to prevent pelvic rotation or tilt. Monitor the spine for compensatory motion and correct if compensation is observed. Common compensations include trunk rotation and extension. Allow the contralateral foot to rest on the floor to provide additional stabilization.

   iii. Resistance: Lower edge of dynamometer is placed on the posterior aspect of the distal thigh at the line extended from the mark 5 cm superior to the patella. Strap is secured around stationary device (e.g., table).

   iv. Instruction: “I’m going to count down from 3 and say go, when you hear the word go, gradually build up your force until you are pushing as hard as you can. This should take about 1-2 seconds. I will let you know when to stop pushing.”

   v. Measure to be used for torque calculation: Length of femur.

c. Abductors

      i. Starting position of participant: Side lying with the test-limb uppermost. Position the test limb with the hip in 0° flexion, extension, abduction, adduction and rotation, and the knee in 0° flexion and extension. Position the non-test limb with the hip and knee in 45° flexion. Pillows should be placed between the legs to maintain position.

         1. If participant is experiencing LBP due to the side lying position, a folded towel may be placed under the trunk, just above the iliac crest to distribute the pressure across the trunk and hip.

      ii. Stabilization: Participant may hold onto the table for stability but not grip tightly. While standing behind the participant, place one hand on the iliac crest to prevent pelvic rotation or tilt. Monitor the spine and limb for compensatory motion and correct if compensation is observed. Common compensations include trunk rotation posteriorly and hip flexion.

      iii. Resistance: Lower edge of dynamometer is placed on the lateral aspect of the distal thigh at the line extended from the mark 5 cm superior to the patella. Strap is secured around the table.

      iv. Instruction: “I’m going to count down from 3 and say go, when you hear the word go, gradually build up your force/push/pull until you are pushing as hard as you can. This should take about 1-2 seconds. I will let you know when to stop pushing.”

      v. Measure to be used for torque calculation: Length of femur.

   d. Adductors

      i. Starting position of participant: Supine with the pelvis in neutral, knees extended and hips in 0° flexion, extension, abduction, adduction and rotation.

      ii. Stabilization: Participant may hold onto the table for stability but not grip tightly. Monitor the spine and limb for compensatory motion and correct if compensation is observed. Common compensations include hip flexion.

      iii. Resistance: Lower edge of dynamometer is placed on the mark 5 cm superior to medial malleolus. Strap is secured to the wall using the vacuum lifter.

      iv. Instruction: “I’m going to count down from 3 and say go, when you hear the word go, gradually build up your force/push/pull until you are pushing as hard as you can. This should take about 1-2 seconds. I will let you know when to stop pushing.”

      v. Measure to be used for torque calculation: Length of femur + length of the tibia.

   e. Medial rotators

      i. Starting position of participant: Seated on a firm table with hips in 90° flexion and 0° abduction, adduction, and rotation; knees flexed to 90° over the edge of the table. If the femur is not in 90° flexion, place a towel roll under the distal end of the femur to maintain the femur in the horizontal plane.

      ii. Stabilization: Participant may hold onto the table for stability but not grip tightly. Monitor the spine and limb for compensatory motion and correct if compensation is observed. Common compensations include hip flexion, abduction or adduction; tibial medial or lateral rotation; knee flexion; trunk lean. Allow the contralateral foot to rest on the floor to provide additional stabilization.

      iii. Resistance: Lower edge of dynamometer is placed on the mark 5 cm superior to lateral malleolus. Strap is secured to the wall using the vacuum lifter.

      iv. Instruction: “I’m going to count down from 3 and say go, when you hear the word go, gradually build up your force until you are pushing as hard as you can. This should take about 1-2 seconds. I will let you know when to stop pushing.”

      v. Measure to be used for torque calculation: Length of tibia.

   f. Lateral rotators

      i. Starting position of participant: Seated on a firm table with hips in 90° flexion and 0° abduction, adduction, and rotation; knees flexed to 90° over the edge of the table. If the femur is not in 90° flexion, place a towel roll under the distal end of the femur to maintain the femur in the horizontal plane.

ii. Stabilization: Participant may hold onto the table for stability but not grip tightly. Monitor the spine and limb for compensatory motion and correct if compensation is observed. Common compensations include hip flexion, abduction or adduction; tibial medial or lateral rotation; knee flexion; trunk lean. Allow the contralateral foot to rest on the floor to provide additional stabilization.

iii. Resistance: Lower edge of dynamometer is placed on the mark 5 cm superior to medial malleolus. Strap is secured to the wall using the vacuum lifter.

iv. Instruction: “I’m going to count down from 3 and say go, when you hear the word go, gradually build up your force until you are pushing as hard as you can. This should take about 1-2 seconds. I will let you know when to stop pushing.”

v. Measure to be used for torque calculation: Length of tibia.
