## Supplement 2 for "Hip Factors have Limited Associations with Pain and Function in People with Low Back Pain"

**Demographics and clinical characteristics of participants included and excluded from the analyses**

| Characteristic | Included (n=79) | Excluded (n=5) | Standardized Effect Size[a] |
|---|---|---|---|
| Age (years) | 42.6 ± 12.9 | 45.8 ± 8.1 | 0.12 |
| Sex no. (%) | | | |
| Male | 30 (38.0) | 2 (40.0) | 0.01 |
| Female | 49 (62.0) | 3 (60.0) | 0.01 |
| BMI ($kg/m^2$) | 24.5 ± 2.6 | 25.3 ± 2.4 | 0.10 |
| LBP type, no. (%) | | | |
| Chronic[b] | 51 (61.6) | 3 (60.0) | 0.02 |
| Recurrent[c] | 28 (35.4) | 2 (40.0) | 0.02 |
| Duration of LBP (years) | 11.2 ± 9.5 | | |
| History of LBP, no. (%)[d] | | | |
| Yes | 63 (79.7) | 4 (80.0) | 0.00 |
| No | 16 (20.3) | 1 (20.0) | 0.00 |
| Function (MODQ, 0-100%)[e] | 22.0 ± 9.2 | 20.4 ± 10.7 | 0.13 |
| LBP (NRS, 0-10)[f] | | | |
| Current | 3.2 ± 1.8 | 3.4 ± 2.4 | 0.09 |
| Average (prior 7 days) | 3.8 ± 1.6 | 4.0 ± 2.0 | 0.10 |
| Worst (prior 7 days) | 5.4 ± 1.9 | 4.8 ± 2.1 | 0.09 |
| Best (prior 7 days) | 1.8 ± 1.5 | 1.5 ± 1.1 | 0.08 |
| Psychological distress (OSPRO-YF, 6-89)[g] | 32.0 ± 11.2 | 36.0 ± 9.4 | 0.14 |

Abbreviations: BMI, body mass index; LBP, low back pain; MODQ, modified Oswestry Disability Questionnaire; NRS, Numeric Rating Scale; OSPRO-YF, Optimal Screening for Prediction of Referral and Outcome Yellow Flag tool.

[a] Standardized effect sizes are reported as Cohen’s d for continuous variables and Cramér’s V (equivalent to φ for 2 × 2 categorical comparisons) for categorical variables.

[b] Chronic LBP was defined as LBP present on greater than ½ the days in the prior 6 months.

[c] Recurrent LBP was defined as LBP present on less than or equal to ½ the days in the prior 6 months.

[d] A history of LBP was defined as LBP that limited performance of daily activities for 3 or more consecutive days or resulted in seeking some form of medical or allied health treatment.

[e] MODQ scores range between 0% (no LBP-related functional limitation) and 100% (maximal LBP-related functional limitation).

[f] NRS scores range between 0 (no pain) and 10 (pain as bad as can be).

[g] OSPRO-YF scores range from 6-89, with higher scores indicating greater pain-related psychological distress.

NOTE: Values represented as mean ± SD unless otherwise indicated.
