## Supplement 3 for "Hip Factors have Limited Associations with Pain and Function in People with Low Back Pain"

**(a)**

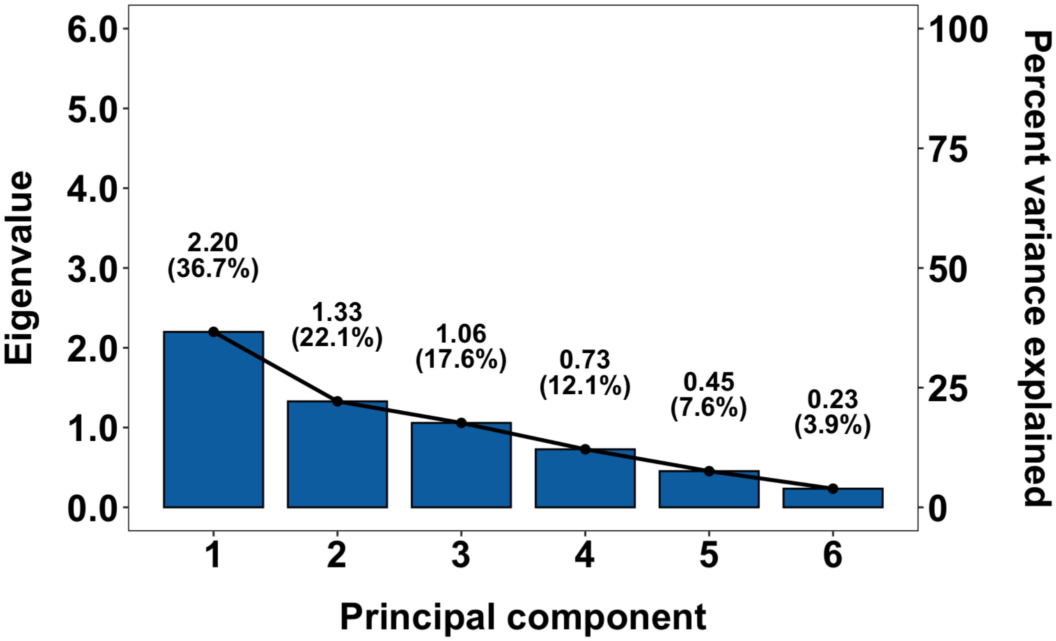



**(b)**

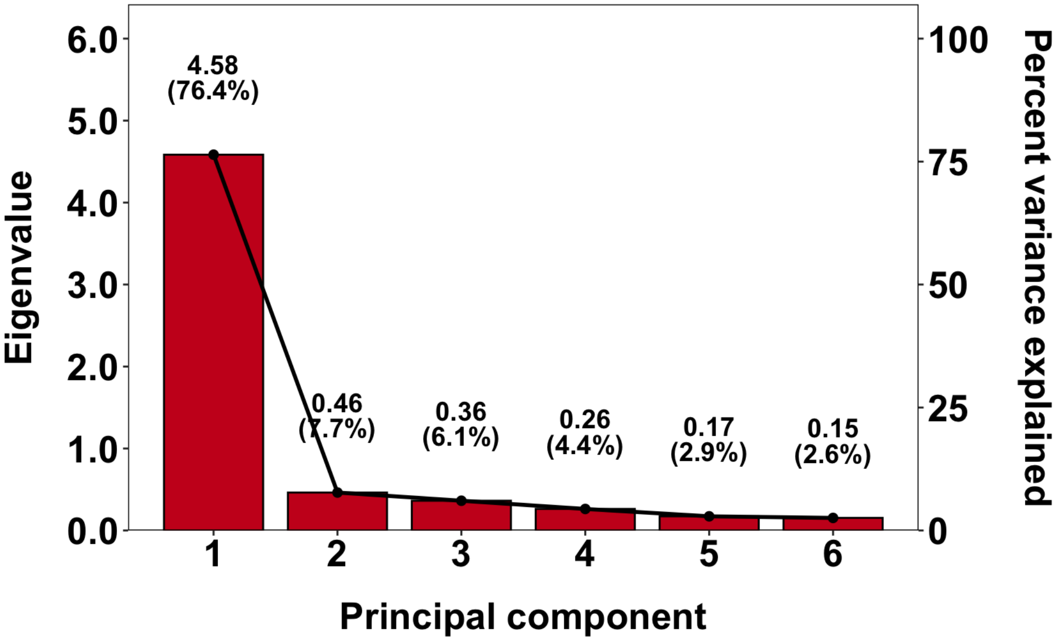



**Scree plots showing the eigenvalues and percent variance explained for the PCA of (a) hip PROM measures and (b) hip strength measures.**
