## Supplement 4 for "Hip Factors have Limited Associations with Pain and Function in People with Low Back Pain"

**Descriptive statistics of the predictors and outcomes included in NRS and MODQ multiple linear regression models**

| *Variable* | Mean ± SD or no. (%) | Min-max values |
| --- | --- | --- |
| *Hip Factors* | | |
| Hip PROM PC1 | 0.00 ± 1.00 | -2.35-4.13 |
| Hip strength PC1 | 0.00 ± 1.00 | -2.11-2.20 |
| Alpha angle (degrees)[a] | 58.32 ± 12.37 | 42.30-93.85 |
| History of hip pain or injury | 32 (40.51) | |
| *Covariates* | | |
| Age (years) | 42.62 ± 12.87 | 21.00-64.00 |
| Female | 49 (62.03) | |
| Psychological distress (OSPRO-YF, 6-89)[b] | 32.04 ± 11.21 | 11.00-57.00 |
| *Primary Outcome* | | |
| Function (MODQ, 0-100%)[c] | 21.95 ± 9.20 | 4.00-48.00 |
| LBP (Average NRS, 0-10)[d] | 3.80 ± 1.56 | 1.00-8.00 |

Abbreviations: NRS, Numeric Rating Scale; MODQ, Modified Oswestry Disability Questionnaire; PROM, passive range of motion; PC, Principal component; OSPRO-YF, Optimal Screening for Prediction of Referral and Outcome Yellow Flag Tool; LBP, low back pain

[a]Alpha angle ≥ 55° considered indicative of a femoral cam deformity.[1]

[b] OSPRO-YF total scores range from 6-89, with higher scores indicating greater psychological distress.

[c] MODQ scores range between 0% (no LBP-related functional limitation) and 100% (maximal LBP-related functional limitation).

[d] NRS scores range between 0 (no pain) and 10 (pain as bad as can be).
