## Supplement 5 for "Hip Factors have Limited Associations with Pain and Function in People with Low Back Pain"

**(a)**

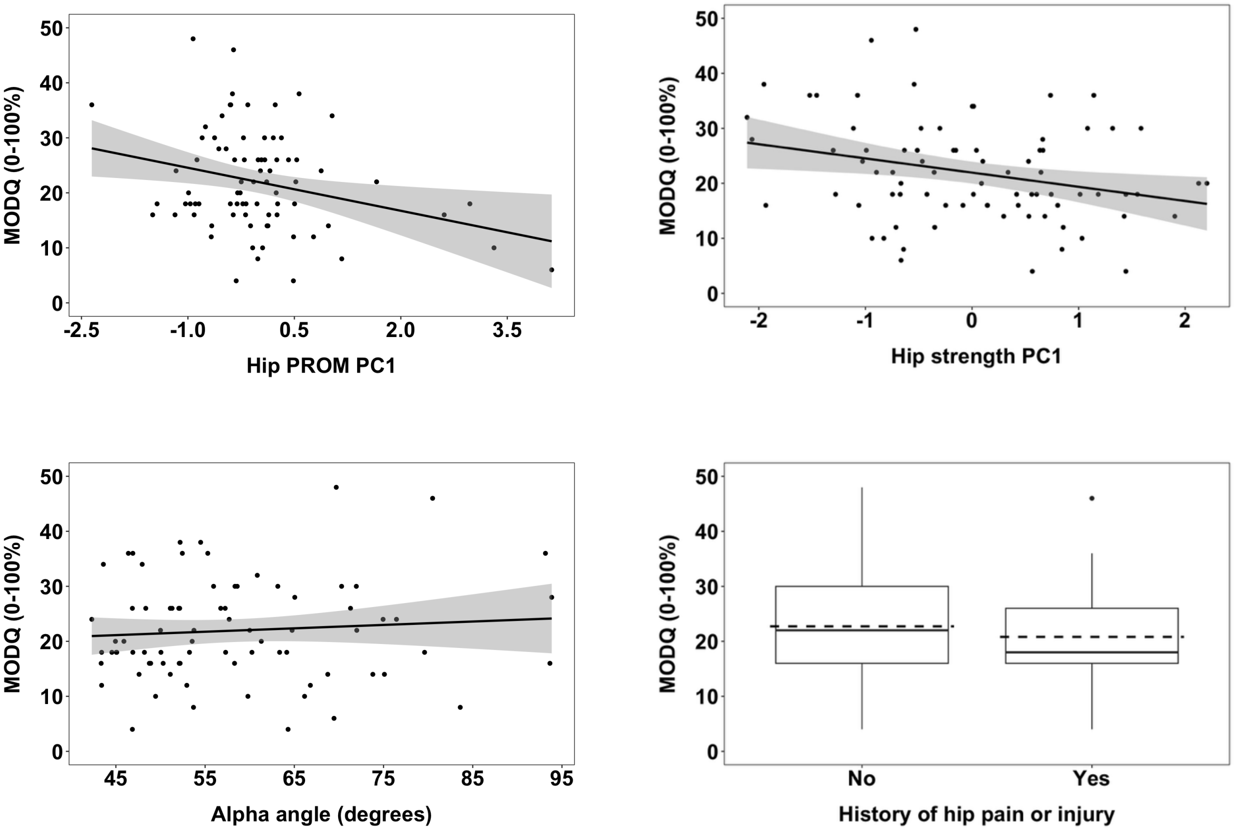


**(b)**

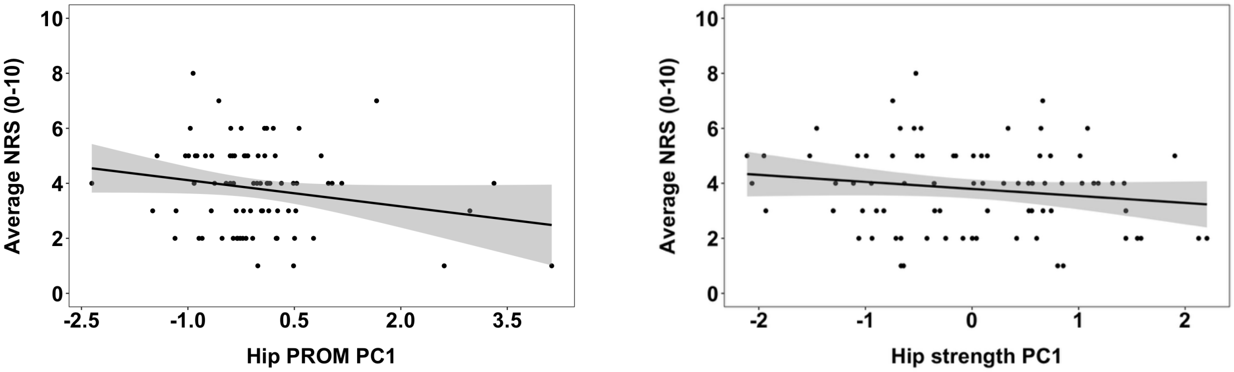

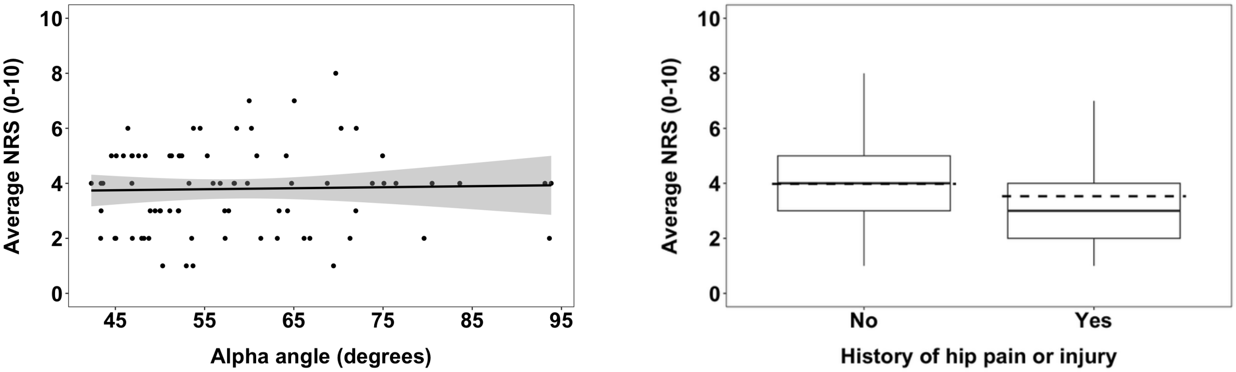


**Scatterplots and boxplots showing the hypothesized relationships between each hip factor category and (a) MODQ score and (b) average NRS score. In the scatterplots, solid lines represent fitted regression lines, and the shaded bands represent the 95% confidence intervals around the fitted regression lines. In the boxplots, solid horizontal lines represent the median, dashed horizontal lines represents the mean, the boxes represent the interquartile range, and vertical lines represent values within 1.5 times the interquatile range.**
